# Protecting Dogs Against Sand Fly Exposure: Individual Benefits but Limited Population-Level Impact of Deltamethrin-Impregnated Collars on Canine *Leishmania infantum* infection in Northeastern Brazil

**DOI:** 10.64898/2026.12.21.26371103

**Authors:** José Flávio Vidal Coutinho, Dayse Caroline Severiano da Cunha, Iraci Duarte de Lima, Ádila Lorena Morais Lima, Ingryd Câmara Morais, Paulo Ricardo Porfírio do Nascimento, Francisco Paulo Freire-Neto, Irina Paula da Silva Oliveira, Glória Regina de Góis Monteiro, Reginaldo Lopes Santana, Joanna Gardel Valverde Galvão, Úrsula Priscila da Silva Torres de Sousa, Marcos Adriano Gomes Rodrigues, Romeika Karla dos Reis Lima, Mary E. Wilson, Eliardo G. Costa, José Wilton Queiroz, Selma Maria Bezerra Jerônimo

**Affiliations:** Instituto de Medicina Tropical do Rio Grande do Norte, Universidade Federal do Rio Grande do Norte, Natal-RN, Brasil; Unidade de Vigilância das Zoonoses Natal-RN, Brasil; Secretaria Estadual de Saúde do RN, Natal-RN, Brasil; Clínica Veterinária Canus & Catus; Departaments of Internal Medicine and Microbiology and Immunology, University of Iowa and the VA Medical Center, Iowa City, IA, USA; Departamento de Estatística, Centro de Ciências Exatas e da Terra, Universidade Federal do Rio Grande do Norte, Natal, RN, Brasil; Departamento de Bioquímica, Centro de Biociências, Universidade Federal do Rio Grande do Norte, Natal, RN, Brasil; Instituto Nacional de Ciência e Tecnologia em Doenças Tropicais-INCT-DT, Natal, RN, Brazil

**Keywords:** Canine visceral leishmaniasis, Leishmania infantum, collars impregnated deltamethrin, Lutzomyia longipalpis, spatial dynamics

## Abstract

**Background:** Dogs are considered the principal domestic reservoir hosts of *Leishmania infantum*, the causative agent of zoonotic visceral leishmaniasis (VL) in Latin America and Europe. In Brazil, control strategies have traditionally combined vector control with the identification and euthanasia of seropositive dogs, although their effectiveness in reducing human transmission remains controversial. Deltamethrin-impregnated collars have demonstrated protective effects under controlled conditions, but evidence of their effectiveness under routine operational conditions remains limited. We evaluated the impact of 4% deltamethrin-impregnated collars on canine serological evidence of *L. infantum* infection and *Lutzomyia longipalpis* abundance in an endemic urban setting in northeastern Brazil.

**Methods/Principal Findings:** A prospective, non-randomized, controlled community intervention study was conducted in two neighborhoods of Natal, Brazil, from 2014 to 2017. Dogs in the intervention area received deltamethrin-impregnated collars, while canine serological surveillance and euthanasia of seropositive animals, when authorized, were conducted in both areas. Four canine serological surveys, one human serosurvey, and 19 months of sand fly monitoring were performed. Spatial patterns of canine serological findings were also investigated. Overall, 11,285 canine evaluations were conducted over 27 months. At baseline, canine seropositivity was 9.9% in the intervention area and 19.6% in the control area, while human seropositivity was 4.4% and 14.3%, respectively. Canine seropositivity was lower in the intervention area at six months (0,4325 (IC95% 0,2383–0,7849), p = 0,0044), but this difference was not sustained at 12 or 27 months. Nevertheless, collared dogs had lower risks of seroconversion at six months (RR 0.47) and 27 months (RR 0.36), however, not at 12 months (RR 0,61; p = 0,0732). Households with collared dogs showed reduced sand fly abundance, with a mean reduction of 15.53 (p = 0.0459) and 2.1-fold fewer monthly captures. Intervention coverage remained below 80%, and 40.6% of collars were lost before replacement. Spatial analysis revealed changes in the distribution of canine serological clusters over

**Conclusions/Significance:** Deltamethrin-impregnated collars were associated with reduced canine seroconversion and household sand fly abundance, suggesting individual protective benefits and localized vector reduction. However, these effects did not translate into sustained population-level impact. Incomplete intervention coverage, substantial collar loss, and inconsistent implementation of canine euthanasia likely constrained the overall effectiveness of the intervention. The findings highlight the distinction between individual protection and population-level control and support integrated One Health strategies combining sustained collar coverage, continuous canine surveillance, effective vector control, and environmental management around households to reduce organic matter accumulation and other potential sand fly breeding and resting habitats.

**Author Summary:** Dogs play an important role in the spread of Leishmania infantum, the protozoa that causes visceral leishmaniasis in both humans and animals. In Brazil, controlling the disease remains challenging. One approach is to use collars containing the insecticide deltamethrin to protect dogs from sand fly bites, thereby reducing infection and potentially limiting transmission. However, their effectiveness under routine field conditions is not well established. We evaluated this strategy in two neighborhoods in Natal, northeastern Brazil, between 2014 and 2017. Dogs in one neighborhood received insecticide-impregnated collars, while both neighborhoods continued to receive routine disease surveillance and other control measures. We conducted repeated blood tests in dogs, assessed human exposure, monitored sand fly populations, and investigated changes in the geographical distribution of canine infection. Collared dogs were less likely to become infected, and households with collared dogs had fewer sand flies. However, these benefits did not produce a sustained reduction in infection across the entire intervention neighborhood. Limited coverage and frequent collar loss may have reduced the impact. Our findings show that collars can protect individual dogs but are insufficient alone to control disease at the community level. Sustained coverage and integrated environmental, vector, and canine control measures are needed.

## 1. Introduction

Visceral leishmaniasis (VL), caused by *Leishmania infantum*, is a major vector-borne disease affecting populations living in socioeconomically vulnerable settings, particularly in tropical and subtropical regions (1,2). However, VL remains an important public health concern in southern Europe, where overlapping outbreaks of human and canine VL have been reported in Spain, France, and Italy (3–5), highlighting the importance of the canine reservoir in maintaining transmission.

Canine VL has a substantial impact on dog populations in both Europe and Latin America (6–8). Although clinical outcomes vary, mortality among untreated dogs can be high, and treatment does not always result in parasitological cure. In a study conducted in France, mortality was approximately 30% among dogs treated with antimonials alone, with improved outcomes following combination therapy (9).

Miltefosine was authorized for the treatment of canine VL in Brazil in 2017. However, its increasing use raises concerns about the potential selection of drug-resistant *L. infantum* strains, particularly because treated dogs may remain parasitized and potentially contribute to the maintenance of resistant parasites. These concerns are supported by evidence of increased parasite resistance to miltefosine and amphotericin B following repeated treatment of an infected dog (10), as well as the identification of a parasite genetic marker associated with miltefosine treatment failure in human VL (11).

In humans, VL remains potentially fatal despite treatment, with a case-fatality rate of approximately 5%, particularly in settings where diagnosis is delayed (12). Undernutrition and immunodeficiency are important factors associated with increased susceptibility to clinical disease in both humans and dogs (13–16).

The epidemiology of VL is further complicated by immunosuppression and the persistence of *L. infantum* in vertebrate hosts. Human coinfection with HIV and *L. infantum* was first described in Europe (17,18) and remains an important concern in Brazil, accounting for approximately 15% of VL cases in some reported series (19–21). Before the widespread availability of antiretroviral therapy, these patients experienced more frequent relapses and higher VL-related mortality (21,22), whereas antiretroviral treatment has substantially reduced the risk of VL among people living with HIV (23), particularly in Brazil, where treatment is universally available free of charge. Similarly, undernutrition and coinfection with tick-borne pathogens have been associated with increased susceptibility to symptomatic canine VL (24,25).

The persistence of *L. infantum* in vertebrate hosts may complicate the interpretation of disease occurrence and transmission patterns. A study in Brazil reported VL occurring decades after individuals had left the endemic regions, leading the authors to consider *L. infantum* as an opportunistic pathogen (14). Findings from studies involving United States military personnel have also provided evidence of potentially long intervals between infection and clinical VL (26,27). These observations indicate that the detection of clinical cases may not accurately reflect the time or location of initial infection, an important consideration for the design and evaluation of control interventions.

In Brazil, autochthonous human and canine VL cases have been reported in all geographic regions (28,29). The adaptability of *Lutzomyia longipalpis* to urban and peridomestic environments, together with the presence of infected dogs, contributes to the maintenance and expansion of transmission in these settings (30). Although vector-mediated transmission is considered the predominant route of infection, alternative transmission mechanisms have also been documented. Human VL cases in non-endemic areas have raised the possibility of vertical transmission (31,32), while several studies have demonstrated vertical transmission of *L. infantum* in dogs, including in settings where competent sand fly vectors are absent (33,34). Nevertheless, this transmission route has received limited attention in Brazilian VL control strategies. Molecular characterization of some canine isolates from the United States identified parasite strains associated with western Europe (35,36). These findings indicate that canine infection dynamics may involve additional transmission mechanisms that should be considered when investigating the epidemiology and control of VL.

Dogs are considered the principal domestic reservoir hosts of *L. infantum* in Brazil, and canine infection frequently precedes the occurrence of human disease in newly endemic areas (37). The identification and euthanasia of dogs with VL remain components of the Brazilian Ministry of Health’s VL control strategy (38). Previous studies have reported that the systematic removal of infected dogs may contribute to reducing canine and human VL incidence (6,39), however, this scenario does not reflect the operational realities faced by surveillance services in Brazil’s complex and highly endemic settings. Nevertheless, this strategy remains controversial, particularly regarding its effectiveness, operational feasibility, and social acceptability (39–43). Moreover, canine surveillance and removal are frequently implemented in response to reported human cases, introducing delays between disease notification and the execution of control measures. This temporal gap is particularly relevant because human infection may precede clinical disease by months or years. Consequently, the environmental conditions and transmission dynamics present when human infection occurred may differ substantially from those encountered when the clinical case is diagnosed. These limitations highlight the need for complementary interventions capable of reducing canine infection and vector exposure before human disease is recognized.

Insecticide-impregnated collars, particularly those containing 4% deltamethrin, have emerged as a complementary strategy for controlling canine VL. Controlled studies have demonstrated substantial anti-feeding activity against sand flies, with reductions in insect bites exceeding 90%, as well as significant insecticidal effects (44,45). Field intervention studies conducted in Europe and Brazil have subsequently evaluated their ability to reduce canine *L. infantum* infection and interrupt transmission, with variable effectiveness at the population level (46–48). These differences may reflect variations in local eco-epidemiological conditions, study designs, intervention coverage, collar retention, and the sustainability of implementation. Therefore, although the protective effects of deltamethrin collars are well established under controlled conditions, their effectiveness in routine community-based control programs requires further investigation.

Furthermore, relatively few studies have specifically investigated whether the use of insecticide-impregnated collars affects household sand fly abundance and infestation rates (49). This is an important knowledge gap because reducing vector abundance in the peridomestic environment could provide benefits beyond individual canine protection. Understanding the relationship between collar use, household vector abundance, and the spatial distribution of canine infection may help identify the operational and environmental factors that influence the effectiveness of community-based VL control strategies.

In this study, we evaluated the effectiveness of 4% deltamethrin-impregnated collars in reducing the incidence of canine seroconversion to *L. infantum* in an endemic urban setting in northeastern Brazil. We also investigated their association with household *L. longipalpis* abundance and infestation, as well as the spatial distribution and temporal dynamics of canine serological findings. By integrating longitudinal canine serological surveys, human serological data, entomological monitoring, and spatial analysis, this study aimed to assess both the individual protective effects and the potential community-level impact of insecticide-impregnated collars under routine operational conditions.

## 2. Methods

### 2.1. Study Areas

The study was conducted between 2014-2017 in the north district of Natal, state of Rio Grande do Norte, Brazil, which is endemic for human and canine VL (Figure 1). The city has a population of 877,739 people (IBGE, www.ibge.gov.br). About 37.8% (303.543 people) of the city population live in the north district. The two locations Boa Esperança (intervention) and Jardim Progresso (control), Figure 1, were chosen based on prior surveillance studies for canine *L. infantum* infection and reports of human VL (50); from herein on we will use the names of control (Jardim Progresso) and intervention (Boa Esperança) areas. The intervention area had a population of 16,444 inhabitants, residing in an area of 246 blocks, whereas the control area had an estimated population of 17,375 inhabitants spread over 247 blocks. The team members of the Zoonosis Surveillance Unit visited the household and aided with recruitment the dog population. Figure 2 shows the number of dogs recruited and loss to follow up, and the ones that were culled in both areas.

**Figure 1.**
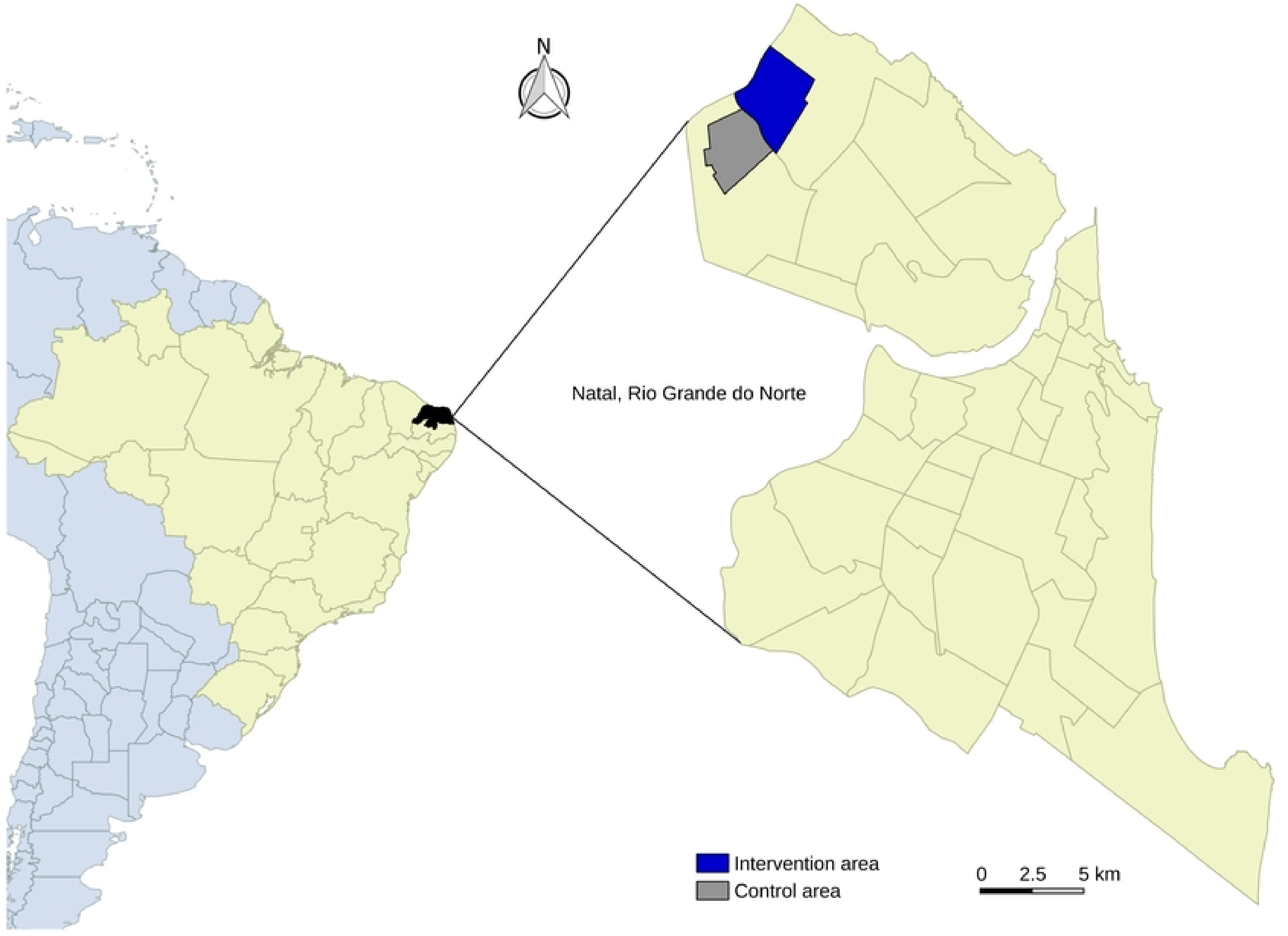

**Figure 2.**
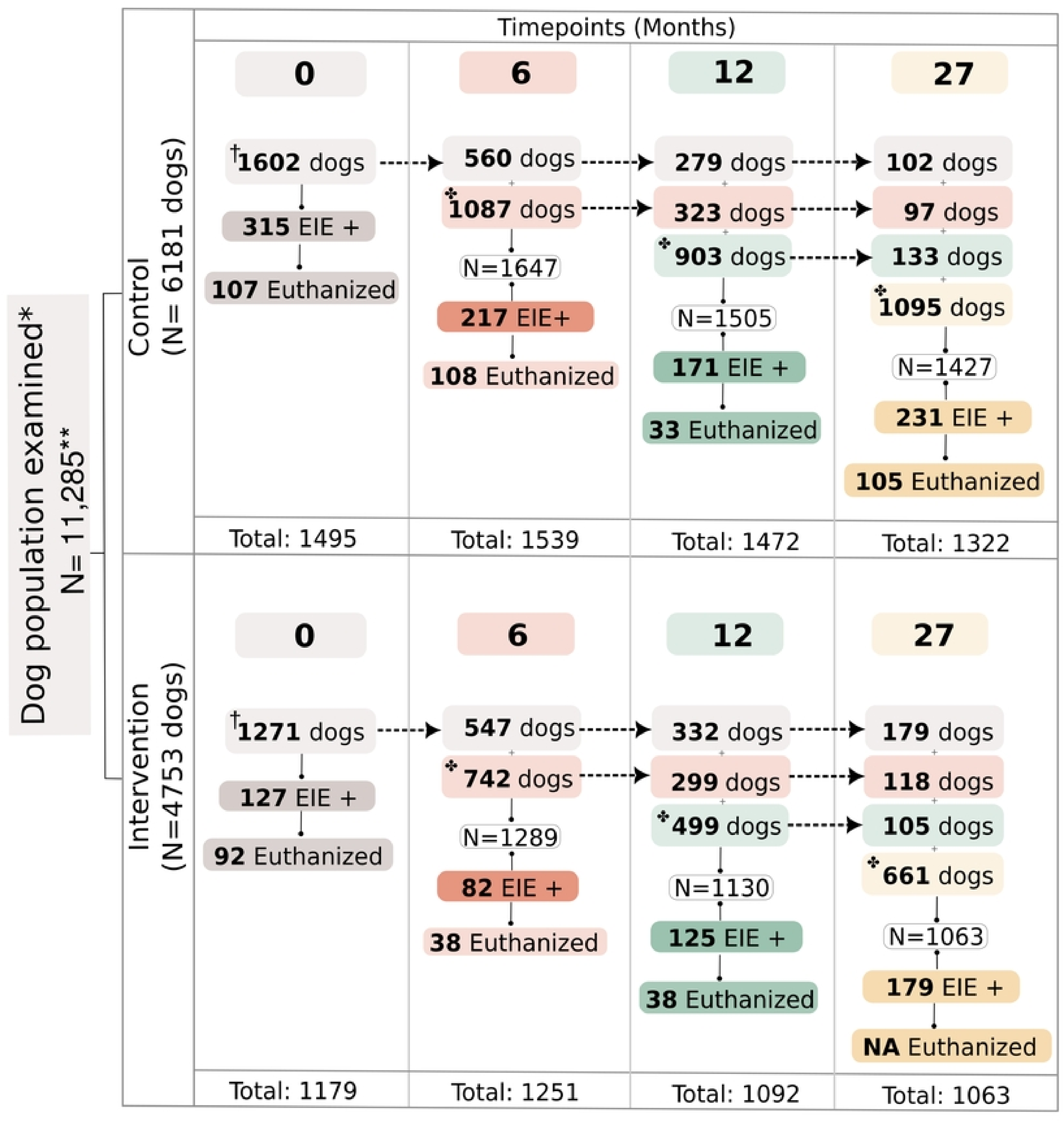

### 2.2. Study Design

A prospective non-randomized intervention study was performed between 2014-2017. All blocks from the intervention (n=246) and control areas (n=247) were visited (Table S1). Dogs belonging to consenting owners received polyvinylchloride (PVC) collars impregnated with 4% deltamethrin (40 mg/g concentration), (Scalibor® ProtectorBands, Intervet). Dogs of consenting owners in the control area were followed without collar application. *L. infantum* serological surveys were performed at the time of recruitment and 6, 12, and 27 months later. Collars were placed at the time of recruitment and replaced after 6 and 12 months. If authorized, by the dog’s owner, VL dogs, with compatible symptoms and with confirmatory serologic testing, were euthanized by a veterinarian from the Zoonosis Surveillance Unit of the Health Secretariat of Natal (Table S2). A cross-sectional study of *L. infantum* infection in humans residing the same house of the recruited dogs at the onset of the study was performed. Information on current and past medical history and vaccination coverage were collected. Blood was drawn and a physical examination was performed.

### 2.3. *Leishmania infantum* serological test

Animals were screened for *L. infantum* infection by using the Rapid Dual Path Platform Test (DPP®). Animals whose samples were positive in the screening test were tested using a confirmatory Enzyme Linked Immunosorbent Assay (ELISA). Both tests were produced by the Bio-Manguinhos Laboratory (Rio de Janeiro, RJ, Brazil).

### 2.4. Sandfly monitoring

The intervention and control areas were monitored for sand flies for 19 months, between August 2014 and February 2016. Flies were captured using CDC light traps in the peridomicile region surrounding 10 properties selected among these with fruit trees, organic debris-trash presence and in proximity of human VL case diagnosed within the last 4 years. In the intervention area, traps were distributed in houses with collared dogs (n=5 houses) and without dogs (n=5 houses). The traps were set at 5 p.m. and collected at 6 a.m. for four consecutive nights. Sand flies were placed in tubes with 70% ethyl alcohol and species were identified using Galati’s classification (51,52). The relative abundance of sand flies – defined as the total number of vectors captured monthly divided by the number of households surveyed – home infestation, defined as the percentage of properties with vectors relative to the total number of properties surveyed, and the relative abundance of male versus female *Lu. longipalpis* were determined.

### 2.5. Spatial base analysis used in data plotting

The maps of the Intervention Area and Control Area subdivisions were generated from the SHAPEs of the census tracts (53).The free software QGIS multiplatform (version 2.18) was used to process the maps, which allowed the visualization, editing and analysis of georeferenced data.

### 2.6. Statistical analysis

Statistical comparisons between population characteristics were done by Chi Square test. *L. infantum* ELISA data were compared between populations as odds ratios, and or relative risk. The impact of collars on sand fly density were compared by linear or logistical regression. The relationship between *L. infantum* infections in dogs and humans within or between the areas were determined with a combination of odds ratios and the Mantel-Haenszel statistic.

The dynamics of spatial autocorrelation of canine *L. infantum* infection by block was performed using a Local Empirical Bayesian Estimator, consisting of the local infection rate weighted by the rates of neighboring blocks. For each map, its Moran Scatter Diagram was drawn, with two-dimensional scatterplot.

Linear models were adjusted with the location dummy variable to evaluate the effect of the presence of collars impregnated with deltamethrin on sand flies assessing relative abundance and household infestation. The means of the monthly series of entomological indicators from the intervention and control areas were compared. The means were stratified considering whether the household had dogs with collars or not. The significance of the local differential effect was determined by Student’s t test.

Odds ratios (ORs) for *L. infantum* infection in humans and dogs were calculated with 95% confidence intervals. A weighting formula was used to compute the Common Odds Ratio (COR), combining data from both areas. Conditional independence between infection status and species was tested Mantel-Haenszel statistic, which adjusts for potential confounders and provides a chi-square and p-value to assess the significance of the findings.

Statistical analyses and graphical representations were performed using R Studio version 1.1.383 and R-System version 3.4.1 software.

### 2.7. Ethical considerations

The protocol was reviewed and approved by the Federal University of Rio Grande do Norte Ethical Committee on human research (CAAE Platform 37529814.1.0000.5537). The protocol for the use of dogs in the research was reviewed and approved by the Research Committee Ethics in the Use of Animals-(CEUA 062/2014). All participants or the legal guardian received information on the research and those who consented were recruited. Only dogs that the owner consented were recruited into the study.

## 3. Results

### 3.1. Human and canine *Leishmania infantum* infection at the onset of study

Canine *L. infantum* infections were initially screened by DPP, and positives were confirmed by ELISA. Human *L. infantum* infection was assessed by an in-house ELISA using soluble leishmania antigens (SLA) from a local isolate. At the onset of the study, 2,873 dogs recruited, 1,271 and 1,602 from the intervention and control areas, respectively, (Fig. 2). Unexpectedly, household characteristics and dog care differed between the two localities (Table 1). Dogs from the intervention area had higher vaccination coverage, had better availability of food and fewer signs of VL (Table 1). Overall, 9.9% in the intervention area and 19.6% of the dogs from control areas tested positive for *L. infantum* infection by serology. The prevalence of *L. infantum* infection was higher in the control than in the intervention area, with an odds ratio of 0.454 (95% CI: 0.364, 0.566), for dogs in the intervention area versus those in the control area, indicating a greater odd of infection in the latter (Table 2).

**Table 1:** Baseline characteristics of canine populations enrolled at the onset of the study.

| Variables | Control area<br>1602 (% of total) | Intervention area<br>1271 (% of total) | p-value |
|---|---|---|---|
| Male/Female | 772/830 (48.2/51.8) | 651/620 (51.2/48.8) | 0.1151 |
| Age |  |  |  |
| < 6 months | 195/1602 (12.2) | 151/1271 (11.9) | 0.8563 |
| 6 months -1 year | 518/1602 (32.3) | 412/1271 (32.4) | 0.9953 |
| 2 to 5 years | 799/1602 (49.9) | 600/1271 (47.2) | 0.1665 |
| >5 years<sup>†</sup> | 90/1602 (5.6) | 108/1271 (8.5) | 0.0031 |
| Mixed/Pure breeds | 1347/173 (88.6/11.4) | 945/281 (77.1/22.9) | <0.0001 |
| Birthplace local/Elsewhere | 394/1072 (26.9/73.1) | 431/787 (35.4/64.6) | <0.0001 |
| Any vaccine/ no vaccines | 995/526 (65.4/34.6) | 898/329 (73.2/26.8) | <0.0001 |
| Vaccines (last 12 months) |  |  |  |
| Rabies vaccine | 926/1521 (60.9) | 831/1227 (67.7) | 0.0876 |
| DHLP -P vaccine†† | 35/1521 (2.3) | 65/1227 (5.3) | <0.0001 |
| Anthelminthic given? (last 12 months)<br>Yes/No | 868/610 (58.7/41.3) | 774/437 (63.9/36.1) | 0.0068 |
| Tick repellant given? (last 12 months)<br>Yes/No | 233/1275 (15.5/84.5) | 339/804 (29.7/70.3) | <0.0001 |
| Signs or symptoms of VL<br>No/Yes * | 1082/328 (76.7/23.3) | 998/236 (80.9/19.1) | 0.0110 |

\* Presence of at least one sign of canine VL: onychogryphosis, alopecia, exfoliative dermatitis, loss of weight, conjunctivitis, ulcer, lymphadenopathy.
† It indicates statistically significant differences between the control and intervention areas.
†† DHLLP-P: polyvalent vaccine against canine distemper virus, leptospirosis, parainfluenza, and infectious canine hepatitis

**Table 2:** Effectiveness of collars impregnated with 4% deltamethrin at 6, 12 and 27 months.

| Time (months) | intervention (**Int**) Control (**Cont**) | Anti Leishmania serology |  |  | OR | P value | **Euthanized dogs (%)** |
|  |  | Positive | Negative | Total |  |  |  |
|---|---|---|---|---|---|---|---|
| **0** | **Int** | 127 | 1144 | 1271 | 0.454 (0.364, 0.566) | <0.0001 | 92/127 (72%) |
|  | **Cont** | 315 | 1287 | 1602 |  |  | 107/315 (34%) |
| **6** | **Int** (Global sample) | 82 | 1207 | 1289 | 0.448 (0.343, 0.584) | <0.0001 | 38 (46.3%) |
|  | **Cont** (Global sample) | 217 | 1430 | 1647 |  |  | 108 (49.7%) |
|  | **Int** (New Recuitment) | 52 | 690 | 742 | 0.514 (0.368, 0.717) | <0.0001 | 24 (46.0%) |
|  | **Cont** (New Recuitment) | 139 | 948 | 1087 |  |  | 71 (51.0%) |
|  | **Int** (follow-up t0) | 30 | 539 | 547 | 0.344 (0.222, 0.533) | <0.0001 | 14(46.7%) |
|  | **Cont** (follow-up t0) | 78 | 482 | 560 |  |  | 37 (47.4%) |
| **12** | **Int** (Global sample) | 125 | 1005 | 1130 | 0.970 (0.760, 1.239) | 0.8092 | 38 (30.4%) |
|  | **Cont** (Global sample) | 171 | 1334 | 1505 |  |  | 33 (19.3%) |
|  | **Int** (New Recuitment) | 67 | 432 | 499 | 1.218 (0.876, 1.694) | 0.2411 | 22 (32.8%) |
|  | **Cont** (New Recuitment) | 102 | 801 | 903 |  |  | 19 (18.6%) |
|  | **Int** (follow-up t0) | 27 | 305 | 332 | 0.735 (0.426, 1.269) | 0.2687 | 0 (0%) |
|  | **Cont** (follow-up t0) | 30 | 249 | 279 |  |  | 7 (23.3%) |
|  | **Int** (follow-up t6) | 31 | 268 | 299 | 0.842 (0.511, 1.389) | 0.5014 | 16 (51.6%) |
|  | **Cont** (follow-up t6) | 39 | 284 | 323 |  |  | 7 (18%) |
| **27** | **Int** (Global sample) | 179 | 884 | 1063 | 1.048 (0.847, 1.298) | 0.6647 | NA |
|  | **Cont** (Global sample) | 231 | 1196 | 1427 |  |  | 105 (45.4%) |
|  | **Int** (New Recuitment) | 127 | 534 | 661 | 1.259 (0.978, 1.620) | 0.0738 | NA |
|  | **Cont** (New Recuitment) | 174 | 921 | 1095 |  |  | 74 (42.5%) |
|  | **Int** (follow-up t0) | 14 | 165 | 179 | 0.636 (0.282, 1.434) | 0.2757 | NA |
|  | **Cont** (follow-up t0) | 12 | 90 | 102 |  |  | 6 (50.0%) |
|  | **Int** (follow-up t6) | 14 | 104 | 118 | 0.591 (0.277, 1.260) | 0.1731 | NA |
|  | **Cont** (follow-up t6) | 18 | 79 | 97 |  |  | 12 (66.7%) |
|  | **Int** (follow-up t12) | 24 | 81 | 105 | 1.163 (0.625, 2.165) | 0.6334 | NA |
|  | **Cont** (follow-up t12) | 27 | 106 | 133 |  |  | 13 (48.0%) |

\* for testing OR=1
Collars were changed at 6 and 12 months after the onset of the study.

At the onset of the study, *L. infantum* seropositivity in humans was 4.4% (51/1156) in the intervention area and 14.36% (80/557) in the control area (Table 3). In the intervention area, the odds of *L. infantum* infection were 2.40 times higher in dogs than in humans, whereas in the control area, they were 1.46 times higher. The common odds ratio (COR) across both areas was 1.78 (95% CI: 1.44–2.19). The Mantel–Haenszel statistic was 27.53 (df = 1, p < 0.001). These findings provide evidence of a statistical association between human and canine *L. infantum* infections (Table 3).

**Table 3:** *Leishmania infantum* seroinfection in humans and dogs at the onset of the study.

| **Area** | **Species** | **Serology** |  | **Total** | **P value** | **OR<sup>1</sup> (95% CI<sup>2</sup>)** | **COR<sup>3</sup> (CI 95%)** |
|  |  | + | - |  |  |  |  |
|---|---|---|---|---|---|---|---|
| Control | Dogs | 315 | 1287 | 1602 | <0.0001 | 1.459 (1.117, 1.906) | 1.776 (1.441, 2.189) |
|  | Humans | 80 | 477 | 557 |  |  |  |
| Intervention | Dogs | 127 | 1144 | 1271 | 0.0055 | 2.405 (1.720, 3.363) |  |
|  | Humans | 51 | 1105 | 1156 |  |  |  |

<sup>1</sup>odds ratio; <sup>2</sup>confidence interval; <sup>3</sup>common odds ratio

### 3.2. Dynamic of canine *L. infantum* infection

During the 27-month observation period, a total of 11,285 dog evaluations were performed, as shown in Fig. 2. The enrolled canine population at onset of the study was re-evaluated 6 and 12 months, coinciding with collar replacement. At the 6-month mark, there was a 53.6% (632/1179) loss to follow up in the intervention area, and 62.5% (935/1,495) in the control area. During the same period, 742 new dogs were enrolled in the intervention area and 1,087 in the control area. Dogs were withdrawn from the study because of adverse reactions or owner’s decision and other causes (Table S3).

The prevalence of *L. infantum* infection at six months was 6.3% in the intervention area and 13.1% in the control area (p = 0.0156). However, at 12 months, no difference was observed, OR 0.970 [95% CI: (0.760 to 1.239)], between the groups (Table 2). At 27 months—approximately nine months after the expected duration of collar efficacy—the estimated OR was 1.048 (95% CI: 0.847 to 1.298), again demonstrating no significant difference in infection status between the intervention and control areas. These analyses incorporated both incident cases among dogs newly enrolled at 6, 12, and 27 months, as well as data from dogs followed longitudinally. Notably, the only time point at which a significant difference in infection status was observed between study arms was at 6 months (Table 2).

Of the dogs initially enrolled, only 102 and 179, respectively, from the control and in the intervention areas were monitored at all four time points: baseline, and follow-ups at 6, 12 and 27 months (Fig. 2). Notably, 40.6% of dogs (222 of 547) dogs followed over time had either lost their collars or had them removed by owners prior to the recommended 6-month interval for replacement interval. The primary causes for collar loss or removal included were adverse reactions, voluntary removal by the owners and incidents such as interactions with other dogs (Table S3).

Seroconversion rates among dogs in the areas are shown in Table 4. Among the 432 dogs that were seronegative at baseline, in the control areas, 33 seroconverted at 6 months (7.6% conversion). In comparison, of the 454 seronegative dogs in the intervention area, 15 seroconverted (3.3%). The estimated relative risk of *L. infantum* seroconversion infection was 0,4325 (IC95% 0,2383–0,7849), p = 0,0044. This indicated that dogs wearing the insecticidal collars had approximately half the risk of becoming *L. infantum* infected when serological testing was used as a diagnostic tool.

**Table 4:** Relative risk (RR) of *L. infantum* seroconversion in dogs at 6, 12 and 27 months.

| **Time<sup>†</sup>** | **Control** | **Intervention** | **p-value\*\*** | **RR (I/C)\*\*\*** |
|---|---|---|---|---|
| **6-months follow up** |  |  |  |  |
| N (seronegative dogs in the previous time) | 432 | 454 |  |  |
| Dogs with DPP® seroconversion | 65 | 26 |  |  |
| Dogs with DPP® and ELISA seroconversion | 33 | 15 |  |  |
| Overall *L. infantum* seroconversion rate | 0.0764 | 0.0330 | **0.0044** | 0.4325 (0.2383, 0.7849) |
| **12-months follow up\*** |  |  |  |  |
| N (seronegative dogs in the previous time) | 303 | 343 |  |  |
| Dogs with DPP® seroconversion | 54 | 66 |  |  |
| Dogs with DPP® and ELISA seroconversion | 29 | 20 |  |  |
| Overall *L. infantum* seroconversion rate | 0.0957 | 0.0583 | 0.0732 | 0.6092 (0.3521, 1.0542) |
| **27 months follow up** |  |  |  |  |
| N (seronegative dogs in the previous time)**** | 99 | 139 |  |  |
| Dogs with DPP® seroconversion | 40 | 26 |  |  |
| Dogs with DPP® and ELISA seroconversion | 10 | 5 |  |  |
| Overall *L. infantum* seroconversion rate | 0.1010 | 0.0359 | **0.0418** | 0.3561 (0.1256, 1.0097) |

† Dogs followed from time 0 and that remained seronegative at each test in subsequent surveys were taken as a sampling base to check the seroconversion rate. Dogs lost throughout the longitudinal study were also left from the sample (N do not appear in the table).
\* Last collar replacement was at 12 months of the beginning of the study.
\*\*p-ELISA z-test comparing proportions between two independent groups (difference between Intervention and Control). p refers to the z-test for the difference in proportions, and it is not the p-value for the RR
\*\*\* RR – Relative risk Intervention/Control and respective 95% confidence interval.
\*\*\*\* Dogs followed minus the ones loss to follow-up between 12 and 27 months and dogs that seroconverted to DPP® at 12 months.

At 12-month follow-up, 29 of the 303 dogs in the control area seroconverted, corresponding to a seroconversion rate of 9.6% (Table 4). In comparison, 20 of 343 dogs in the intervention area seroconverted (5.8%). The relative risk (RR) of seroconversion in the intervention group compared to the control group was 0.6092 (p = 0.0732),

At 27 months of follow-up, a further reduction in the relative risk (RR) of seroconversion was observed between the intervention and control areas, with an RR of 0.3561 (p = 0.0418), despite more than one year having passed since the last collar replacement (Table 4). In the control area, 10.1% of the 99 dogs monitored seroconverted, compared to 3.59% (5 of 139) in the intervention area (Table 4).

### 3.3. Spatial dynamics of dog *L. infantum* infection

To evaluate potential spatial clustering of *L. infantum* infection among dogs, we analyzed the distribution of cases at the block level within each neighborhood. Figure 3 presents maps identifying blocks containing seropositive dogs. Using empirical Bayesian estimation to calculate the number of cases per block, and Moran’s I statistic to assess spatial autocorrelation, the neighborhood averages are displayed on the y-axis. Block values are represented using color-coded boxplots: red squares indicate values between the median and the third quartile; green squares represent values between the third quartile and the upper whisker; and black squares denote outliers above this upper limit. The estimated correlation coefficients, representing deviations in case counts for each block relative to the mean of its immediate neighbors, are shown in Figs. 3a, 3b, and 3c for the control area, and Figs. 3g, 3h, and 3i for the intervention area. Corresponding scatter plots are displayed in Figs. 3d, 3e, and 3f for the control area, and Figs. 3j, 3k, and 3l for the intervention area.

**Figure 3.**
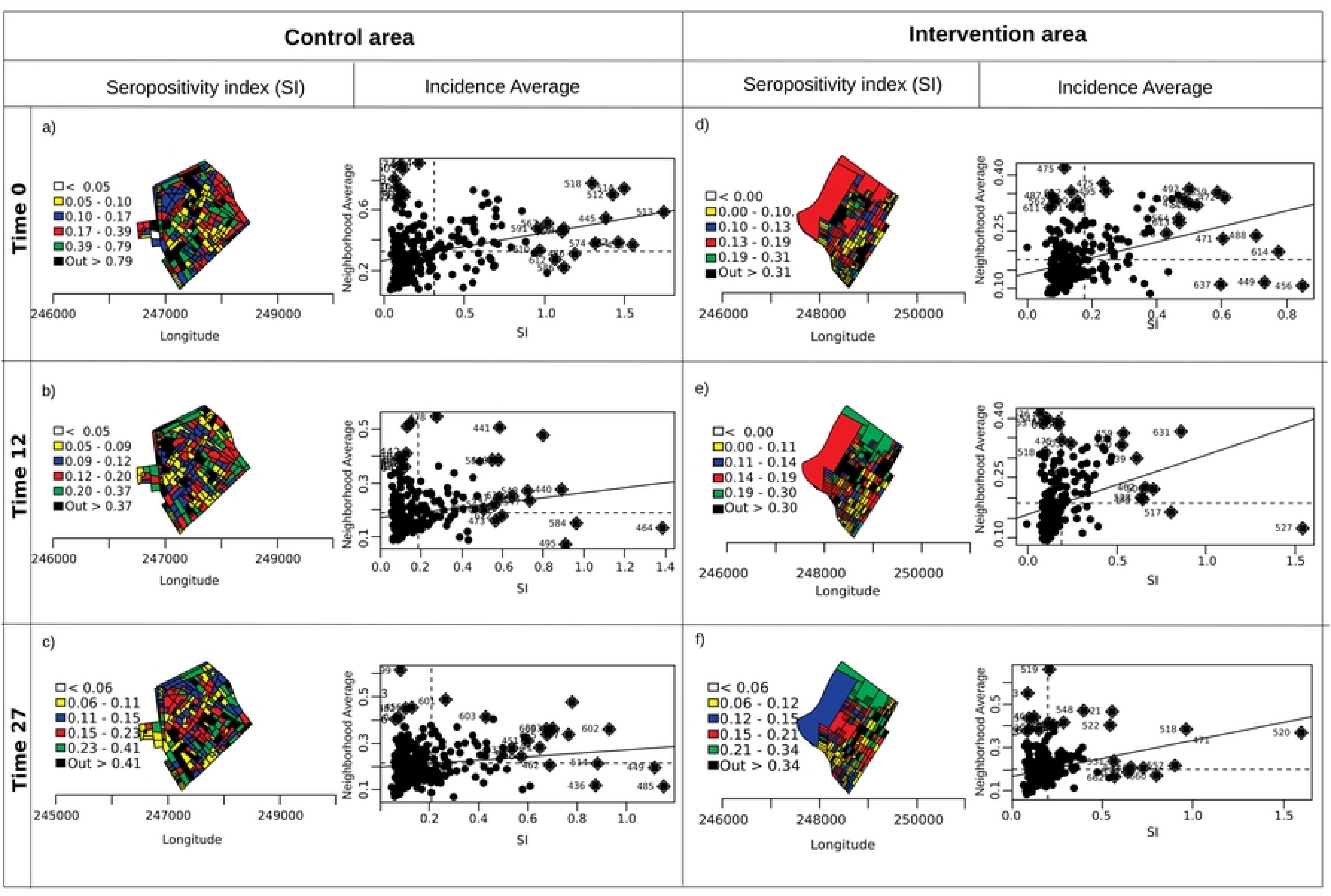

In the control area at baseline (time 0), blocks with a spatial index above 0.79 were classified as outliers, as illustrated in the Moran scatterplots (Fig. 3d).

Blocks with high ordinate values indicated spatial clustering of infection, where adjacent blocks also exhibited high infection rates, whereas blocks with ordinate values near zero were spatially isolated in terms of infection. For instance, as shown in Fig. 3d, blocks 512, 514, and 518 were identified as outliers with neighboring blocks displaying high average incidence, indicating spatial autocorrelation. In contrast, blocks 586 and 612 were also outliers but had neighboring blocks with low average incidence, reflecting spatial independence.

At baseline, 23 outlier blocks were identified in the control area, of which 18 (78.3%) exhibited spatial autocorrelation and 5 (21.7%) did not (Table S4). After 12 months, although the threshold infection rate defining outliers decreased to 0.37, the number of outlier blocks increased to 26, with 18 (69.2%) showing spatial autocorrelation and 8 (30.8%) remaining spatially independent. By 27 months, the threshold for outlier classification rose again to 0.41, and the number of outlier blocks increased further to 30, including 19 (63.3%) with spatial autocorrelation and 11 (36.7%) without evidence of spatial grouping (Table S4).

Clusters might be more readily identifiable in regions with low case numbers, whereas areas with higher infection densities may approach saturation, potentially masking clustering patterns. At baseline, the intervention area exhibited outlier blocks with indices above 0.31, a threshold lower than that observed in the control area alone. Notably, a high number of outlier blocks (n = 32) were detected, of which 24 (75%) demonstrated spatial clustering and 8 (25%) did not exhibit spatial autocorrelation (Figs. 3g–l and Table S4). These findings suggest that the model is sensitive in detecting clusters even when canine *L. infantum* infection rates are relatively low. At 12 months, the threshold for defining outlier blocks remained similar, with a limit of 0.3.

The number of quadrants with the highest counts of *L. infantum* infection remained constant at 32 at 12 months, of which 27 (84.4%) formed clusters exhibiting spatial autocorrelation, while 5 (15.6%) were spatially isolated (Table S4). At 27 months, the threshold index for outlier blocks increased to greater than 0.34 compared to 12 months, although the total number of outlier blocks decreased to 22. Among these, 15 (68.2%) demonstrated spatial autocorrelation and 7 (31.8%) did not (Table S4).

The recurrence of outlier blocks over time was relatively low in the control area. Of the 23 outlier blocks identified at baseline, only 2 (8.7%) remained classified as outliers at 12 months (Table S4). Furthermore, at 27 months, only 2 of the 26 outlier blocks from 12 months (7.7%) retained their outlier status. In the intervention area, the persistence of clusters between time points was also low. Only one-fifth of the outlier blocks identified at baseline were classified as outliers again at 12 months. Specifically, of the 32 outlier blocks at baseline, 6 (18.7%) continued to exhibit increasing infection rates at 12 months.

Between 12 and 27 months, there was greater stability in cluster recurrence, with 7 of the 32 (21.9%) blocks identified as outliers at 12 months maintaining this status at the end of the study (Table S4).

### 3.4. Impact of impregned collar on sand fly prevalence and distribution

Over the 19-month entomological monitoring period, 725 CDC light-trap nights were conducted in the control area and 697 in the intervention area. A total of 816 *Lu. longipalpis* specimens were captured in the control area, compared with 770 specimens in the intervention area. Analysis using a linear model showed no difference in the average *Lu. longipalpis* captured in the control versus intervention areas, (mean difference 3.62; p = 0.5281). There was no difference in the average relative abundance of *Lu. longipalpis* in the intervention and control areas (mean difference 0.29, p = 0.625).

No significant difference in the overall household infestation between the control and the intervention areas (mean difference of -11.26; p = 0.059). However, when households without dogs from the intervention area were compared to the control area, significantly higher sand fly infestation was observed in the former (Estimate = + 21.17 sand flies/household; p = 0.0029), Table 5. This indicates that in the absence of dogs wearing insecticide collar, the average infestation level in the intervention was 21.17 per household higher than the control area. Furthermore, within the intervention area, household with collared dogs had significantly lower infestation level compared to dogs without dogs, with a mean reduction of 15.53 sand flies, (p = 0.0459), Table 5.

**Table 5:** Coefficients from the household infestation (*Lu. Longipalpis*) analysis, adjusted using a linear model with the dummy variable.

|  | Estimate | Std Error | t-value | p-value |
|---|---|---|---|---|
| Intercept | 30.2632 | 6.9578 | 4.350 | 6.24e-05 *** |
| Households without dogs from the Intervention vs households from the Control area | 21.1696 | 6.7723 | 3.126 | **0.002875 \*\*** |
| Households with dogs from Intervention area vs Control area | 5.6433 | 6.7723 | 0.833 | 0.408420 |
| Households with dogs vs Household with dogs with collars from the Intervention area | -15.5263 | 7.5007 | -2.070 | **0.04590** \* |
| Time | 1.8041 | 0.5048 | 3.574 | **0.000759 \*\*\*** |

Significant codes: 0 ‘\*\*\*’ 0.001 ‘\*\*’ 0.01 ‘\*’ 0.05 ‘.’ 0.1 ‘ ’ 1
Residual standard error: 20.87 on 53 degrees of freedom
Multiple R-squared: 0.305, Adjusted R-squared: 0.2656
F-statistic: 7.752 on 4 and 53 DF, p-value: 0.00022
Ten CDC light traps were placed monthly, for 19 months, in the intervention and control areas, withing the intervention area 5 CDC light traps were placed in dogs with collars and 5 without any dogs in the household. Household without dogs from the intervention area had more sand flies trapped than the control area.
Household without dogs in the same intervention area had more sand flies than in the areas with collared dogs.

Furthermore, the mean number of *Lu. longipalpis* captured per household each month was analyzed using a time-series regression model. A 2.1-fold reduction in the mean number of phlebotomine sand flies was observed in households with dogs wearing insecticide-impregnated collars, compared to households without dogs.

Households without dogs had a mean vector count of 4.97 ± 4.3 sand flies per month, whereas households with collared dogs had a significantly lower mean of 2.4 ± 2.0. The time series analysis showed reduced variability in sand fly counts in households with collared dogs (standard deviation = 2.0), compared to households without dogs (standard deviation = 4.3), indicating an attenuation in vector population fluctuations in the presence of the intervention.

## 4. Discussion

Canine visceral leishmaniasis (VL) caused by *L. infantum* remains a public health concern in Europe and Latin America, affecting dogs in both low-income and middle-class households (50,54,55). In Brazil, control strategies historically relied on culling infected dogs, partly because treatment was unavailable or not permitted and because of concerns about the limited number of drugs available for human VL (6,41,56–58). More recently, the Brazilian Ministry of Health authorized miltefosine for canine VL treatment (59–61). In addition, allopurinol, a purine analogue, has also widely used for long-term treatment (62). Allopurinol interferes with purine salvage, RNA metabolism, and protein synthesis, exerting predominantly parasitostatic rather than parasiticidal activity (60,63,64); Although xanthine oxidoreductase has been implicated in the regulation of macrophage IL-1β secretion following NLRP3 inflammasome activation, the contribution of this mechanism to allopurinol’s clinical effects in canine VL remains uncertain (65). Relapses may occur, and persistently infected dogs can remain potential parasite reservoirs, even with low parasite burdens (66).

In addition, the increasing use of miltefosine in dogs raises concerns about the selection of drug-resistant *L. infantum*. Resistance has emerged following miltefosine use for human VL in India, while its long-term efficacy for cutaneous leishmaniasis in Brazil remains uncertain (67,68). Reduced susceptibility to miltefosine has been documented in Brazilian clinical isolates and associated with treatment failure. The Miltefosine Sensitivity Locus (MSL) has also been proposed as a potential marker of treatment outcome, although its predictive value remains under investigation (11)(69)(70). Furthermore, increased resistance to miltefosine and amphotericin B was reported in *L. infantum* isolates recovered from a dog following treatment with miltefosine and allopurinol (10). These findings reinforce the need for drug-susceptibility surveillance and for new therapeutic approaches, including combination regimens, as used in tuberculosis treatment (67).

Although a previous serological survey found similar levels of canine *L. infantum* infection in the two study areas, infection rates differed substantially at the beginning of the present study. Such fluctuations have also been reported in longitudinal studies and may reflect seasonal variation in vector density (71,72), canine demographic turnover and movement (47,57), and seroconversion among dogs in the prepatent phase of infection (73). Vertical and horizontal transmission may also contribute to parasite maintenance and remain insufficiently documented, particularly in areas with competent sand fly vectors, such as Natal (34,74). These findings observed, after our study was initiated, show the dynamics and fluctuations of *L. infantum* infection in dogs.

Differences in canine population management and preventive practices may have contributed to the higher infection rate in the control area. Nevertheless, sand fly population dynamics were comparable between the two areas, suggesting similar overall vector pressure, although this does not necessarily imply equivalent exposure among individual dogs. These findings highlight the complexity of *L. infantum* transmission, which involves vector exposure, canine population dynamics, animal management, and potentially non-vector transmission routes. Even where human VL incidence is relatively low, high levels of canine infection may sustain parasite circulation.

Spatial modeling can help identify areas with elevated or increasing VL risk and guide surveillance. In Rio Grande do Norte, a hierarchical Bayesian analysis of human VL cases from 2007 to 2020 demonstrated substantial geographical heterogeneity, identifying municipalities higher-level risk (75). Although these municipality-level findings cannot directly predict household transmission, they provide a framework for prioritizing areas for more detailed entomological and epidemiological investigation. The data generated by this current study is a model for intervention, since it basically identifies the global landscape of *L .infantum* infection in a large endemic area, prior to occurrence of disease.

The mass deployment of 4% deltamethrin-impregnated collars significantly reduced canine *L. infantum* infection at six months, but this protective effect was not sustained at the population level, for several reasons. A reduction in canine infection was also observed in the control area during the first year, potentially reflecting concurrent dog culling and health education activities, which complicate attribution of the observed changes exclusively to collar deployment.

Overall, collars had limited effectiveness in reducing canine VL transmission at the population level under the hyperendemic and socioeconomically vulnerable conditions of this study. Nevertheless, the reduction in infection risk among collared dogs supports their use as a complementary measure within integrated control strategies. Previous studies have also reported variable results: Reithinger et al. (2004), in a randomized cohort of 441 dogs, and Leite et al. (2018) found limited effects on canine infection (46,47), whereas Kazimoto et al. (2018) reported a significant reduction in canine seroprevalence in the intervention area after six months (76).

Incomplete coverage was an important operational constraint, with approximately 80% of the target canine population recruited. Inaccessible households, owner refusal, aggressive dogs, and logistical difficulties in collar placement limited recruitment. Mathematical models indicate that coverage exceeding 80%, together with prompt replacement of lost or expired collars and inclusion of newly introduced dogs, may be required to achieve substantial epidemiological effects on canine and human transmission (46,77,78). Collar loss and loss to follow-up further reduced the duration of protection. These challenges are consistent with the 58% loss to follow-up reported by Kazimoto et al. (2018) and the progressive collar loss described by Leite et al. (2018) (47)(76).

Despite these limitations, collared dogs followed throughout the study had a significantly lower incidence of *L. infantum* infection, with approximately half the risk observed among dogs in the control area at six months. A residual insecticidal effect beyond this period may also have contributed to protection, although this possibility requires further investigation (79). Thus, our findings distinguish the individual protective benefit of collars from the more challenging goal of achieving sustained population-level reductions in transmission.

The Bayesian model of canine *L. infantum* infection at the census-block level, combined with Moran’s I spatial analysis, identified areas with distinct patterns of infection risk. Fine-scale spatial analyses can improve the assessment of local ecoepidemiological vulnerability, complementing broader geographical models that may conceal substantial environmental heterogeneity. Urban microenvironments, including animal shelters that attract blood-seeking sand flies and vacant lots containing organic matter and vegetation, may provide favorable conditions for vector development and persistence (80,81).

The limited recurrence of spatial clusters across successive assessments suggests that the distribution of canine infection risk changed over time, with new high-risk areas emerging as previously identified clusters disappeared. Previous studies have associated VL transmission risk with dog population density and the presence of competent reservoir hosts, which may contribute to increases in the basic reproduction number (R₀)(73,82–84). The observed changes may reflect the turnover of highly infectious dogs through natural mortality or removal by public health services, followed by the emergence of new priority areas. These findings support repeated spatial assessments rather than reliance on a single mapping exercise.

Residual insecticidal activity may also have influenced *Lu. longipalpis* density and household infestation in areas where dogs wore collars. A reduction in entomological indicators was similarly reported by Silva et al. (2018) in two hyperendemic areas (49). However, in the present study, household infestation among houses without dogs was significantly higher in the intervention area than in the control area, potentially contributing to the higher overall vector infestation observed there. Previous studies in the same area documented sand fly feeding on both dogs and humans (85), emphasizing that canine-focused interventions may not sufficiently reduce vector exposure in households without dogs.

Several limitations should be considered when interpreting these findings. The non-randomized design and differences in baseline canine seroprevalence may have influenced estimates of intervention effectiveness. Although a survey conducted one year earlier found similar seroprevalence in both neighborhoods, substantial demographic turnover in canine populations, particularly among free-roaming dogs, may affect population composition and cross-sectional estimates over time. Recent infrastructure improvements, including road paving and expanded sanitation, may also have differentially altered environmental conditions and sand fly habitats. These factors, together with differences in canine management, incomplete collar coverage, and collar loss, may have contributed to the observed findings.

Not all infected dogs were removed during the study, potentially allowing continued parasite circulation. In addition, vertical transmission was not specifically assessed, despite growing evidence that transplacental transmission may contribute to *L. infantum* maintenance in canine populations. Logistical and operational challenges also limited intervention implementation (86). Although these limitations prevent definitive causal attribution of population-level changes to collar deployment, the longitudinal assessment of canine serology, household sand fly abundance, and spatial patterns provides valuable evidence of the challenges of sustained vector control under routine conditions in highly endemic settings.

Effective VL control requires integrated and sustained public health policies and interinstitutional collaboration, combining environmental management, responsible dog population management, measures to reduce vector exposure— including insecticide-impregnated collars or repellents—and continuous health education. Our findings indicate that collars can reduce the risk of infection in individual dogs, but their population-level impact depends on high and sustained coverage and must be considered alongside other measures addressing the multiple pathways and environmental determinants of *L. infantum* transmission.

## Data Availability

The data is presented as tables or figures in the manuscript.

